# Integrating UK Biobank proteomics and Mendelian randomisation to investigate cognitive function and Alzheimer’s disease

**DOI:** 10.64898/2026.12.09.26370035

**Authors:** Jonny P Flint, Saffron J Hiscox, Charlotte J Miles, Emma Duerr, Rosie M Walker

## Abstract

**Background:** Circulating proteins may provide insight into biological pathways underlying individual differences in cognitive function and their relationship with Alzheimer’s disease (AD) risk. We integrated observational proteomics with bidirectional Mendelian randomisation (MR) and Bayesian colocalisation to identify cognition-associated plasma proteins and investigate their potential causal relationships with cognitive phenotypes and AD.

**Methods:** Plasma levels of 2,922 proteins measured using the Olink Explore 3072 platform were examined in relation to general cognitive function (*g*) in 3,441 UK Biobank participants. Proteins associated with *g* after multiple-testing correction were subsequently investigated using bidirectional two-sample MR to assess potentially causal relationships with AD and multiple cognitive phenotypes. Significant MR associations were further evaluated using Bayesian colocalisation, including multi-signal Sum of Single Effects (SuSiE) analyses.

**Results:** The levels of 96 proteins were significantly associated with *g*. These were enriched for proteins involved in immune and inflammatory signalling, and predominantly in the direction that higher protein levels were associated with poorer cognitive performance. Forward MR indicated potentially causal effects of 10 of these proteins on AD susceptibility, and four on crystallized knowledge. PILRA showed the clearest convergent evidence: higher genetically predicted PILRA levels were associated with increased AD risk and lower crystallized knowledge, with multi-signal colocalisation supporting a shared PILRA–AD causal signal (PP.H4 = 0.986). LILRA5 was associated with lower AD risk and showed strong colocalisation with AD (PP.H4 = 0.980). By contrast, GDF15 was associated with increased AD risk, but colocalisation supported distinct causal signals. Reverse MR identified multiple associations between genetic propensity for crystallized knowledge and circulating protein levels.

**Conclusions:** General cognitive function was observationally associated with an immune- and inflammation-enriched circulating proteomic signature, but only a subset of associated proteins showed genetic evidence consistent with a causal role in AD susceptibility. Combining observational proteomics, bidirectional MR and colocalisation identified associations supported by complementary lines of evidence, permitting the prioritisation of candidates for further investigation.

## Introduction

Higher cognitive function in midlife is associated with better cognitive outcomes and a lower risk of dementia in later life (Valenzuela, 2006), yet the biological mechanisms underlying this association remain incompletely understood. This raises the possibility that mechanisms contributing to inter-individual differences in cognitive function may also influence susceptibility to Alzheimer’s disease (AD), even before measurable cognitive decline has begun. Identifying such shared mechanisms may therefore provide insight into the biological processes underlying dementia risk and potential opportunities for earlier intervention.

Recent advances in high-throughput proteomic technologies, including the SomaScan and Olink platforms, have enabled the simultaneous quantification of thousands of circulating proteins and substantially expanded opportunities for biomarker discovery. Unlike genetic variants, circulating protein levels reflect dynamic biological activity and represent proximal products of gene expression (Sun et al., 2018; Sun et al., 2023). Previous studies have identified cross-sectional associations between circulating proteins and both general and domain-specific measures of cognitive function (Gadd et al., 2022; Harris et al., 2020; Tin et al., 2023; Walker et al., 2024; Bhattacharyya et al., 2025). Longitudinal studies have further identified proteomic associations with cognitive ageing and decline (Lindbohm et al., 2022; Gong et al., 2025).

Although observational proteomic studies can provide valuable biological insights, they remain susceptible to confounding and reverse causation. Mendelian randomisation (MR) has therefore emerged as a powerful approach for strengthening causal inference by using genetic variants as instrumental variables to proxy lifelong differences in protein levels (Burgess et al., 2015). MR can, however, only be performed for proteins with suitable genetic instruments, and its findings depend on factors such as instrument strength and the validity of underlying assumptions (Sanderson et al., 2022). Combining observational and MR approaches therefore provides complementary evidence, enabling the identification of cognition-associated proteins and the prioritisation of those with genetic evidence supporting a potentially causal role.

Previous studies combining observational proteomics with Mendelian randomisation have identified circulating proteins associated with cognitive function and subsequently investigated their potential causal relationships with neurological outcomes. Tin et al. (2023) identified cognition-associated plasma proteins and found evidence that higher genetically predicted NECTIN2 levels were associated with increased AD risk. Similarly, Walker et al. (2024) reported cognition-associated proteins, including CA14, to be potentially causally associated with hippocampal volume and stroke risk. Together, these findings demonstrate how integrating observational proteomic associations with MR can identify proteins relevant to both cognitive function and neurodegenerative disease.

The present study combined observational and genetic epidemiological approaches to investigate the biological mechanisms underlying individual differences in cognitive function and their relationship with AD susceptibility. Using the large-scale UK Biobank proteomics dataset (Sun et al., 2023) together with recent GWASs that have substantially increased the availability of genetic instruments for MR analyses, we combined observational proteomics, Mendelian randomisation, and genetic colocalisation analyses to identify and prioritise cognition-associated proteins. We examined associations between 2,922 plasma proteins and general cognitive function (*g*) in 3,441 participants and used enrichment analyses to characterise biological pathways represented among cognition-associated proteins. We then performed bidirectional two-sample MR and colocalisation analyses to investigate potential causal associations between these proteins, cognitive phenotypes, and AD. By integrating evidence across observational associations, MR, and colocalisation, we sought to prioritise proteins and pathways showing convergent evidence for involvement in inter-individual differences in cognitive function and AD risk.

## Methods

### Sample information

The UK Biobank (UKB) is a population-based cohort comprising approximately 500,000 individuals aged 40–69 years at the time of recruitment (2006 – 2010) (Bycroft, 2018). Upon recruitment, participants attended one of 22 assessment centres, where they completed touchscreen questionnaires, provided biological samples, and underwent a range of physical measurements, including anthropometrics, blood pressure, and other health-related assessments (Sudlow et al, 2015). An overview of the study design and analytical workflow is presented in Figure 1. For the present study, participants were included if they had Olink proteomics data and had completed the four cognitive tests required to calculate “*g*,” the general cognitive factor (Lyall et al., 2016). To ensure independence of observations and reduce confounding due to population structure, only unrelated individuals (Field ID [FI: 22021]) of White-European ancestry were included (FI: 21000). Participants who had withdrawn from UKB were excluded from this study. This resulted in an analytical sample of 3,441 participants.

**Figure 1.**
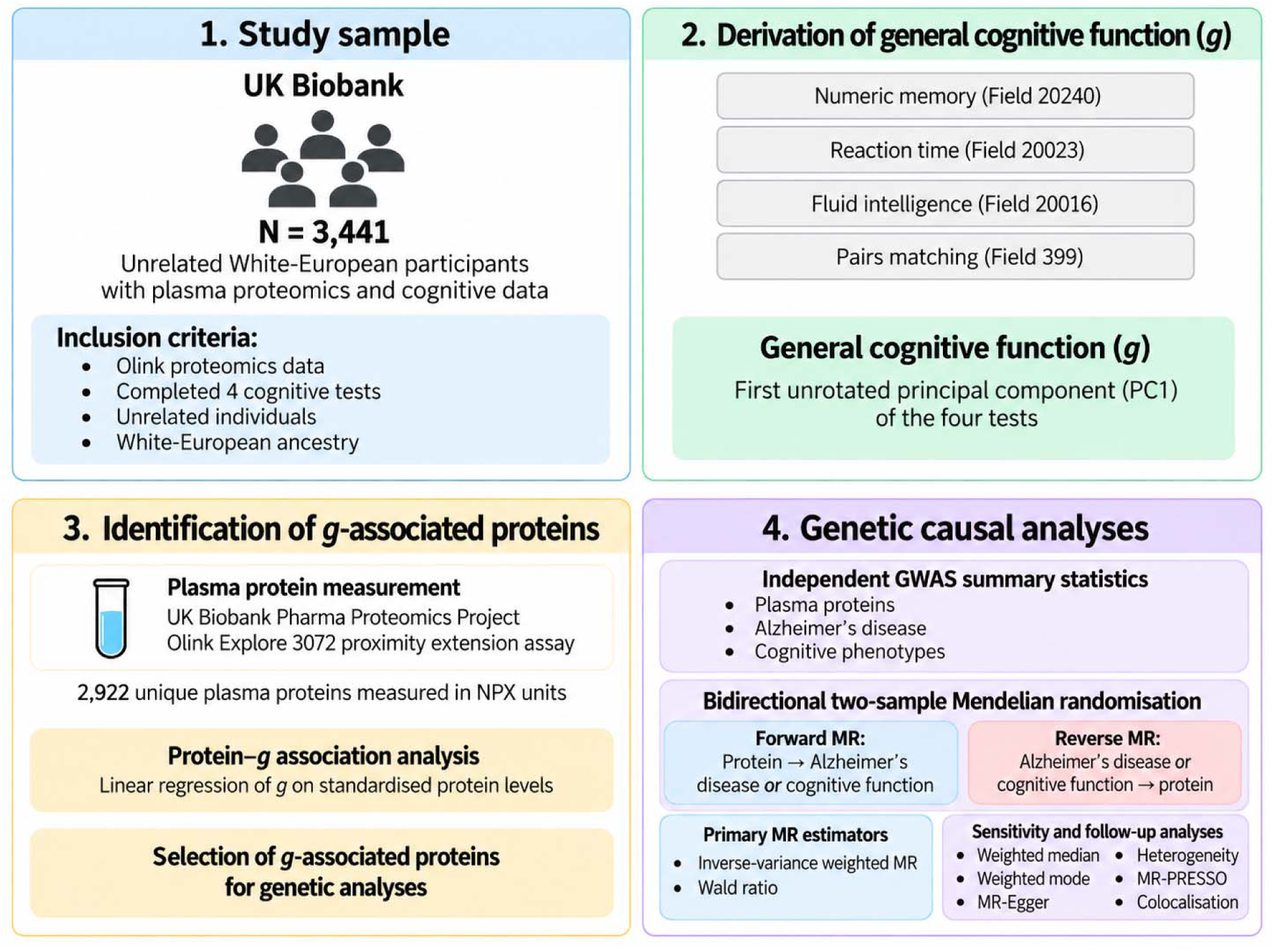
Overview of the study design and analytical workflow. General cognitive function (*g*) was derived as the first unrotated principal component of four cognitive tests in UK Biobank participants with plasma proteomic data from instance 0. Associations between 2,922 plasma proteins and *g* were examined observationally, and *g*-associated proteins were subsequently investigated for their association with AD susceptibility and cognitive function using bidirectional two-sample Mendelian randomisation (MR). A range of sensitivity analyses were used to assess the robustness of MR findings, and Bayesian colocalisation analyses were performed to assess evidence for shared causal variants. AD = Alzheimer’s disease; GWAS = genome-wide association study; IVW = inverse-variance weighted; MR = Mendelian randomisation; pQTL = protein quantitative trait locus.

The UKB was granted ethical approval from the North-west Multi-Centre Research Ethics Committee (reference number: 16/NW/0274), and all participants provided written informed consent. This research was performed under application 106223.

### Assessment of cognitive function

General cognitive function, *g*, was calculated as the first unrotated principal component of four cognitive tests administered via a computerised touchscreen interface at the baseline visit (instance 0), following the approach of Lyall et al. (2016). The contributing tests were numeric memory (FI: 20240), reaction time (FI: 20023), fluid intelligence/verbal-numerical reasoning (FI: 20016), and pairs matching (FI: 399) – details of each test and the pre-processing steps applied prior to principal components analysis (PCA) can be found in Supplementary Methods.

### Measurement of plasma protein levels

Plasma protein levels were measured at baseline in UK Biobank participants by the UK Biobank Pharma Proteomics Project (UKB-PPP) using the Olink Explore 3072 proximity extension assay (Sun et al., 2023). This data has undergone extensive quality control and normalisation. It is supplied in the form of normalised protein expression (NPX) values. Data for 2,922 proteins were included in the present analyses. Further information about the generation of the UKB proteomic dataset, including the selection of participants for inclusion, is provided in the Supplementary Methods.

### Assessment of socio-demographic variables

Participants’ ages were derived from their date of birth and date of attendance at the assessment centre (FI: 21022). Participants’ sex was determined from a combination of health records and self-report (FI: 31). Years in education was inferred from the highest qualification that participants reported achieving at instance 0 (FI: 6138). Qualification categories were converted into equivalent years in education using established standards defined by the International Standard Classification of Education (ISCED) (Amin et al., 2022).

### White blood cell (WBC) measurement

WBC counts were measured from blood samples collected at baseline (instance 0). Absolute blood cell counts were quantified using a Beckman Coulter LH 750 haematology analyser (Beckman Coulter, Brea, CA), reported in units of 10^9^ cells per litre. WBC quantification and data quality control have been described previously (Welsh et al., 2018). In this study, absolute counts of lymphocytes, neutrophils, and monocytes (FI: 30120, 30140, 30130) were included in sensitivity analyses. Eosinophils and basophils were not included to minimise model overfitting.

### Kidney function

Estimated glomerular filtration rate (eGFR) was calculated using the CKD-EPI 2021 creatinine-cystatin C equation (Inker & Titan, 2021), using serum creatinine (FI: 30700) and cystatin C (FI:30720) values from instance 0.

### Identification of “*g*”-associated proteins

Linear regression models were performed to assess the association between the levels of 2,922 unique plasma proteins and the derived *g* score. In these models, *g* was modelled as the outcome variable, and the standardised protein level (mean=0, SD=1) was the predictor-of-interest. The primary models included age, age^2^, and sex as covariates.

To account for multiple testing whilst accounting for non-independence between proteins, the Meff method (Li and Ji, 2005) was employed. This method calculates the effective number of independent tests and adjusts the significance threshold to maintain a 5% family-wise error rate. This resulted in an adjusted significance threshold of *p*<3.74×10^-5^.

### Sensitivity analyses

Sensitivity analyses were conducted to assess the robustness of the observed protein–cognition associations following adjustment for additional covariates that may influence plasma protein levels and/or cognitive performance. These additional models separately adjusted for WBCs (neutrophils, lymphocytes, and monocytes), educational attainment, and kidney function using eGFR. An additional sensitivity analysis excluded participants who were selected by the UKB-PPP consortium who were enriched for a range of diseases. Sensitivity analysis results were compared with the results of the primary analyses by examining correlations between effect sizes using Pearson correlation analysis.

### Functional enrichment analysis

The biological functions and tissue-specific expression patterns of g-associated proteins were assessed using the GENE2FUNC module of FUMA (Watanabe et al., 2017), with all 2,922 measured proteins used as the background set. Analyses included Gene Ontology, KEGG pathway, and GTEx tissue-expression enrichment. Statistical significance was defined using Benjamini–Hochberg false discovery rate (FDR) corrected significance threshold of *p* < 0.05. Further details are provided in the Supplementary Methods.

### Mendelian randomisation to assess potentially causal associations between g-associated protein levels and AD and cognitive outcomes

To investigate potentially causal relationships between the proteins identified as being observationally associated with general cognitive function (*g*) and AD and cognitive traits, we performed bidirectional two-sample MR. Forward MR evaluated genetically predicted protein abundance as the exposure and either AD or a cognitive phenotype as the outcome, whereas reverse MR evaluated genetic liability to AD or cognitive function as the exposure and circulating protein abundance as the outcome. Analyses were conducted and reported in accordance with STROBE-MR guidelines,with further methodological details provided in the Supplementary Methods.

Genetic instruments for protein abundance were obtained from the UK Biobank Pharma Proteomics Project (UKB-PPP; Sun et al., 2023) and restricted to genome-wide significant cis-pQTLs (*p* < 5 × 10^−8^) within ±1 Mb of the encoding gene. Variants were LD-clumped at *r*^2^ < 0.001, variants within the major histocompatibility complex (MHC) and apolipoprotein E (*APOE*) regions were excluded, and only instruments with F-statistics >10 were retained, reducing the likelihood of weak instrument bias.

The primary AD genetic dataset was the recent Alzheimer and Dementia Biobank (EADB) consensus meta-analysis, comprising 75,638 cases and 1,043,805 controls, (Cohorts for Heart and Aging Research in Genomic Epidemiology [CHARGE] Consortium & FinnGen Consortium, 2026). The primary cognitive phenotypes assessed by MR were derived from GWAS summary statistics reported by Londono-Correa et al. (2026), who used Genomic Structural Equation Modelling (Genomic SEM) to distinguish genetic components of cognitive function. Four phenotypes were examined: crystallized knowledge (Gc_corr) and fluid reasoning (Gf_corr), derived from a correlated genetic factor model that allowed these domains to share genetic variance with each other and with reaction time (representing processing speed); and crystallized knowledge (Gc_u) and fluid reasoning (Gf_u), representing the unique genetic components of crystallized and fluid cognitive abilities. Specifically, Gc_u captured genetic variance in crystallized knowledge independent of fluid reasoning and reaction time, whereas Gf_u captured genetic variance in fluid reasoning independent of reaction time (Table 1).

**Table 1.**
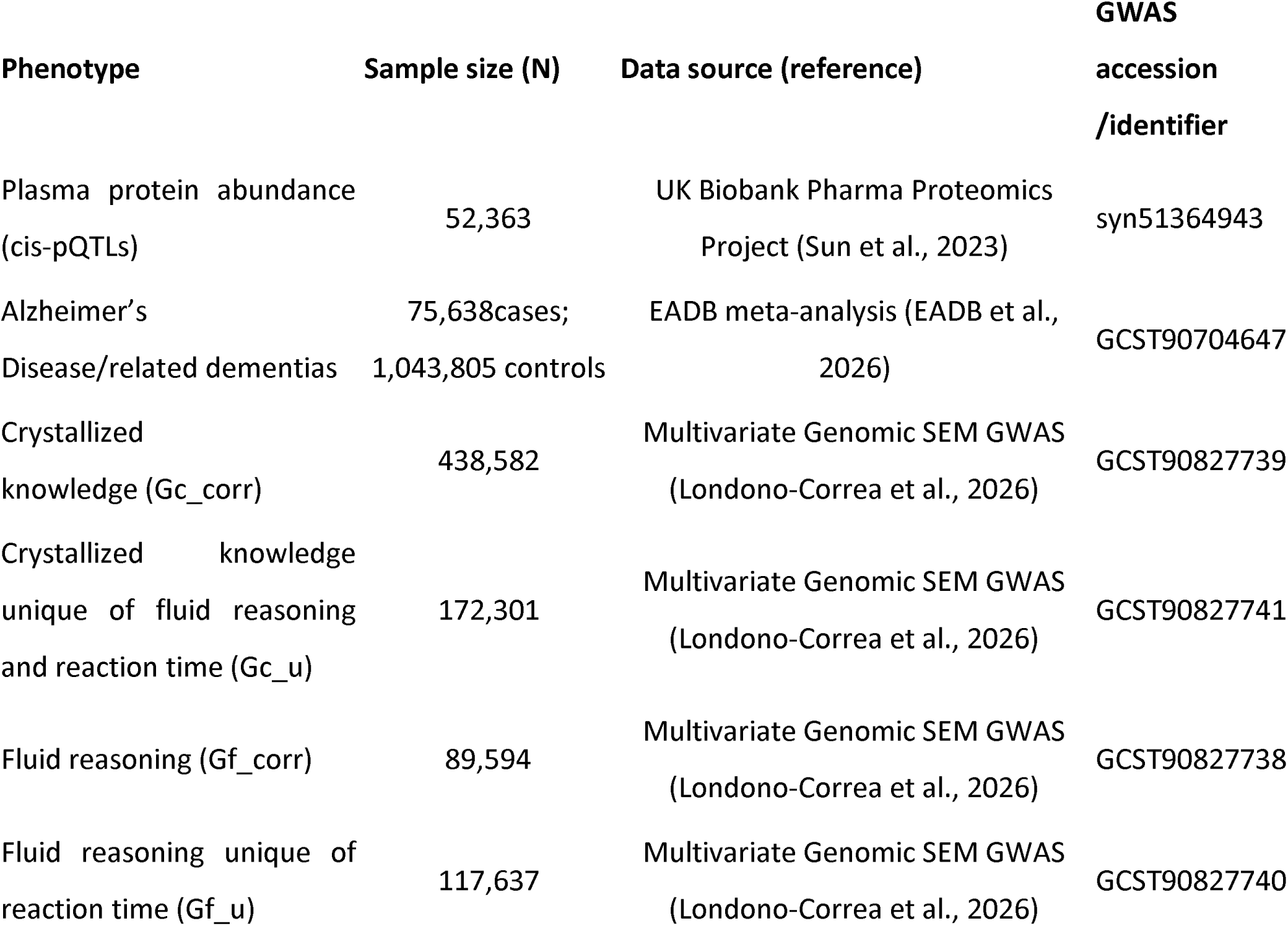
Primary genetic datasets used for Mendelian randomisation analyses.

Secondary analyses used additional AD and cognitive GWAS datasets to assess consistency across alternative datasets and phenotype definitions, evaluating all observationally selected proteins for which suitable MR estimates were available (Supplementary Table 1). To assess robustness to the choice of protein instrument source, MR analyses were additionally performed using independent cis-pQTL instruments from the INTERVAL study (Sun et al., 2018) for all observationally selected proteins for which suitable INTERVAL instruments were available.

For single-variant instruments, MR was performed using the Wald ratio. Where more than one variant was available, inverse-variance weighted (IVW) MR was considered the primary estimator, and robustness was assessed by calculating weighted-median, weighted-mode, and MR-Egger estimates. Heterogeneity, pleiotropy, leave-one-out, and MR-PRESSO analyses were performed where applicable (Burgess et al., 2016; Yavorska & Burgess, 2017; Verbanck, 2017).

A Benjamini–Hochberg FDR correction with FDR-adjusted *p* < 0.05 considered statistically significant. Primary inference was based on the primary AD and Gc/Gf outcomes; analyses using additional AD and cognitive GWAS datasets were considered secondary.

### Bayesian colocalisation analyses

Bayesian colocalisation analyses were performed to assess whether FDR-significant forward and reverse MR associations were consistent with a shared causal variant contributing to both protein level and either AD susceptibility or cognitive function. Analyses were performed using the R package coloc (Giambartolomei et al., 2014), initially using the approximate Bayes factor (ABF) approach (coloc.abf) within ±250 kb and ±1 Mb windows. PP.H4 ≥ 0.80 was considered strong evidence of colocalisation.

Because the ABF approach assumes a single causal variant per trait, significant primary MR associations were additionally evaluated using Sum of Single Effects (SuSiE)-based colocalisation (coloc.susie) to account for multiple causal signals (Wallace, 2021). Associations for which no credible SuSiE signal was identified for one, or both traits were considered non-evaluable by SuSiE, although ABF colocalisation results remained available for these associations. Reverse cognition-to-protein associations were evaluated locus-by-locus because the variants used as instruments for cognitive phenotypes were located in multiple independent genomic loci.

## Results

### Plasma protein associations with general cognitive function

We examined associations between circulating plasma protein levels and general cognitive function (*g*) in 3,441 UK Biobank participants. Of 2,922 proteins tested, 852 were nominally associated with *g* (*p* < 0.05; Supplementary Table 2), and 96 remained significant after correction for multiple testing using a Meff-adjusted significance threshold (*p* < 3.74 × 10^−5^; Supplementary Table 3). Associations were strongly directionally asymmetric: 93 of the 96 significant proteins were negatively associated with *g*. The most significant association was observed for GDF15 (β = −0.164, 95% CI = −0.210 to −0.118, *p* = 2.97 × 10^−12^). The three positively associated proteins were PLTP (β = 0.101, 95% CI = 0.058 to 0.143, *p* = 3.31 × 10^−6^), CA14 (β = 0.098, 95% CI = 0.055 to 0.141, *p* = 6.97 × 10^−6^), and RGMA (β = 0.091, 95% CI = 0.051 to 0.131, *p* = 1.13 × 10^−5^).

### Sensitivity analyses

Protein–cognition associations were highly consistent across sensitivity analyses adjusting for white blood cell composition, educational attainment and kidney function, and after excluding UKB-PPP consortium-selected participants (Supplementary Tables 4–7). Effect estimates were strongly correlated with the primary model (*r* = 0.963–0.985), and all 96 proteins retained concordant directions of effect and nominal significance.

After accounting for multiple testing, 63 proteins remained significant after adjustment for white blood cell composition, 10 after adjustment for educational attainment, 43 after adjustment for eGFR, and 45 after exclusion of UKB-PPP consortium-selected participants. Five additional proteins became significantly associated with *g* in sensitivity analyses: NCS1 after adjustment for white blood cell composition; ART3, MMP3 and DPP7 after adjustment for eGFR; and CFP after the exclusion of UKB-PPP consortium-selected participants.

### Functional enrichment analyses

Functional enrichment analyses were performed to investigate the tissue-specific expression patterns and biological functions of proteins associated with *g*. Tissue-expression analyses identified significant enrichment across several tissues, including lung, spleen, adipose tissue, small intestine, thyroid and whole blood, with the strongest enrichment observed in lung (all FDR-adjusted *p* < 0.05; Supplementary Table 8).

Gene Ontology and KEGG analyses indicated prominent enrichment for immune- and inflammatory-related processes. Among the most significant terms were defence and immune responses, cytokine-mediated signalling, inflammatory response, and CD4-positive T-cell differentiation and activation. Enrichment was also observed for cell-surface and external plasma-membrane components and molecular transducer activity, while cytokine–cytokine receptor interaction was significantly enriched in the KEGG analyses (all FDR-adjusted *p* < 0.05; Supplementary Table 9).

### Forward MR: assessing the effect of protein levels on Alzheimer’s disease risk and cognitive phenotypes

Of the 96 proteins associated with *g* in the observational analyses (Figure 2A), MR estimates were available for 87 proteins for AD and 84 proteins for each cognitive phenotype (Supplementary Table 10). Following correction for multiple testing, 14 protein–outcome associations involving twelve unique proteins remained significant: 10 with AD, 3 with Gc_corr, and 1 with Gc_u. No associations with Gf_corr or Gf_u survived multiple testing correction (Figure 2B).

**Figure 2.**
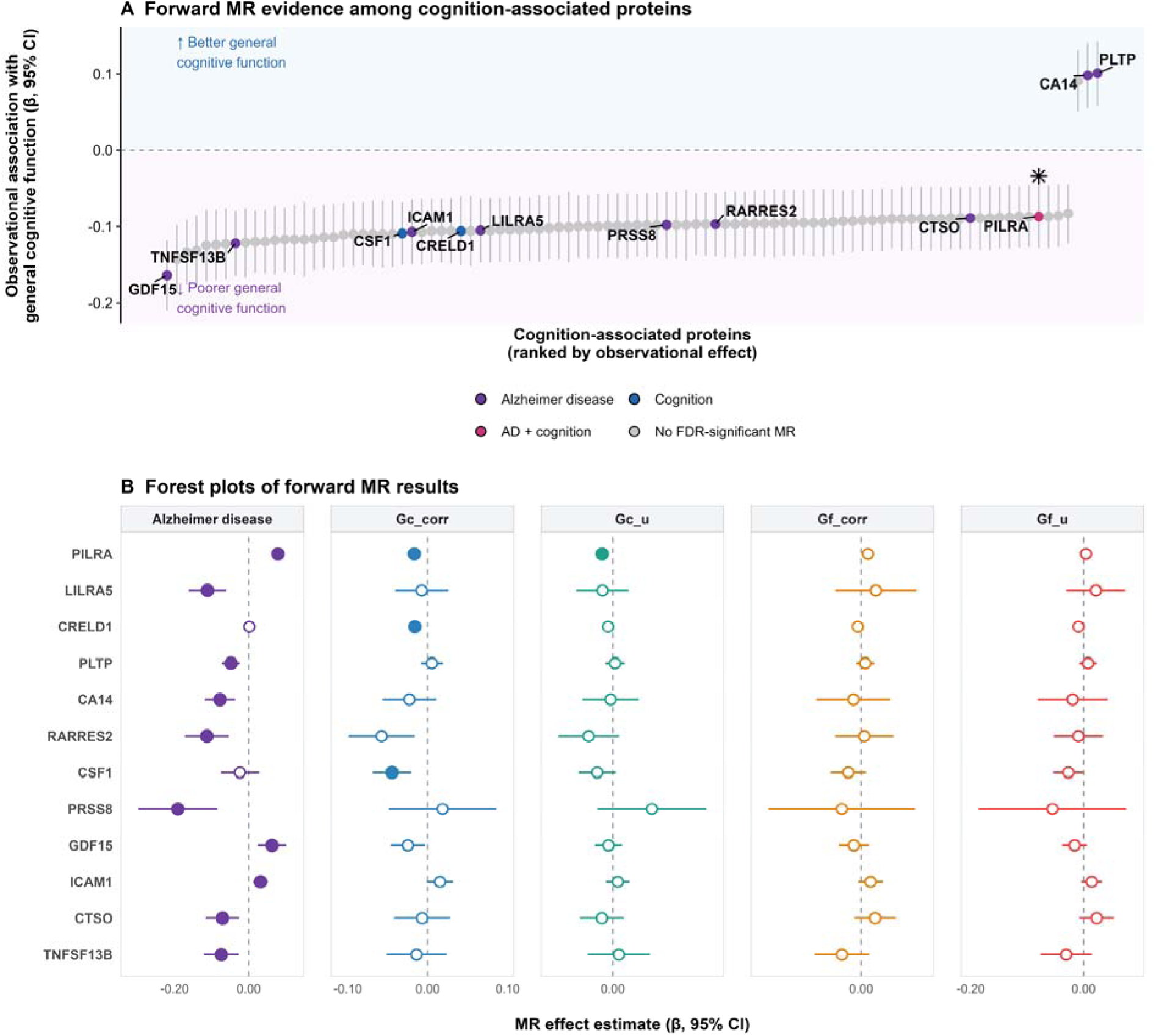
Forward Mendelian randomisation (MR) assessment of the effect of circulating protein levels on Alzheimer’s disease (AD) susceptibility and cognitive function. **(A)** Summary of forward MR findings for proteins ranked according to their observational association with general cognitive function (*g*). Points represent observational effect estimates (β) and 95% confidence intervals (CIs) for the association between plasma protein concentrations and *g*, while colours indicate evidence from forward MR analyses: AD susceptibility only (purple), cognition only (blue), both AD susceptibility and cognitive function (red), or no false discovery rate (FDR)-significant MR association (grey). The asterisk denotes strong evidence of colocalisation between the protein and outcome genetic signals (posterior probability of a shared causal variant, PP.H4 ≥ 0.80). The horizontal dashed line indicates the null observational effect (β = 0). **(B)** Forest plots of forward MR estimates for proteins showing potentially causal effects on AD susceptibility and cognitive function. Points represent MR effect estimates (β), and horizontal lines indicate 95% CIs; where CIs are not visible, they are narrower than the plotted points. The vertical dashed line denotes the null (β = 0). Filled points indicate associations that survived FDR correction, whereas open points indicate associations that did not. Cognitive outcomes comprise overall crystallized knowledge (Gc_corr), crystallized knowledge independent of shared genetic variance with fluid reasoning and reaction time (Gc_u), overall fluid reasoning (Gf_corr), and fluid reasoning independent of shared genetic variance with reaction time (Gf_u).

For AD, the most statistically significant association was observed for PILRA, with higher genetically predicted PILRA levels associated with increased odds of AD (OR = 1.08, 95% CI = 1.07–1.09, FDR-adjusted *p* = 1.18 × 10^−^³). Higher GDF15 and ICAM1 levels were also associated with increased AD risk, whereas higher PRSS8, RARRES2, LILRA5, CA14, TNFSF13B, CTSO and PLTP levels were associated with lower risk.

For cognitive outcomes, significant associations were observed for crystallized knowledge (Gc_corr and Gc_u), but not for fluid reasoning (Gf_corr and Gf_u; all FDR-adjusted *p* ≥ 0.061). Higher genetically predicted CRELD1, PILRA and CSF1 levels were associated with lower Gc_corr, with the strongest statistical evidence observed for CRELD1 (β = −0.016, 95% CI = −0.024 to −0.009, FDR-adjusted *p* = 0.0056). Higher PILRA levels were additionally associated with lower Gc_u (β = −0.019, 95% CI = −0.029 to −0.009, FDR-adjusted *p* = 0.0497).

Secondary analyses using the alternative AD GWASs (Bellenguez et al., 2022; Kunkle et al., 2019; Wightman et al., 2021), supported several of the primary findings. All 10 proteins associated with AD using the primary AD GWAS (Cohorts for Heart and Aging Research in Genomic Epidemiology [CHARGE] Consortium & FinnGen Consortium, 2026), showed directionally concordant effects across the three secondary datasets, with six surviving multiple testing correction in at least one analysis. PILRA, GDF15 and LILRA5 showed the strongest replication, with directionally concordant significant associations across all three secondary GWASs. Support across secondary cognitive phenotypes was more limited, although the inverse association between CSF1 levels and cognitive function was also observed when using genetic instruments from a GWAS of common executive function (Supplementary Table 11).

### Robustness analyses for forward MR findings

For all 14 associations identified using the primary AD and cognition GWASs, effect estimates were directionally concordant across IVW, weighted-median, weighted-mode and MR-Egger methods. Furthermore, no association changed direction in leave-one-out analyses (Supplementary Table 12).

### MR assumption checks for forward MR findings

Evidence of heterogeneity was observed for PILRA–AD, LILRA5–AD, PLTP–AD, GDF15–AD and PILRA–Gc_corr (all *p* ≤ 0.016; Supplementary Table 13). The MR-Egger intercept indicated potential directional pleiotropy for PILRA–AD (*p* = 0.049; Supplementary Table 15). MR-PRESSO identified outlier variants for LILRA5–AD, PLTP–AD and GDF15–AD; following correction, all three associations remained directionally consistent and statistically significant. MR-PRESSO global tests were also significant for PILRA–AD and PILRA–Gc_corr, although no individual outlier was identified for correction (Supplementary Table 15).

### Reverse Mendelian randomisation: assessing the effect of Alzheimer’s disease susceptibility and cognitive phenotypes on protein levels

Reverse MR was performed only where at least one suitable instrument was available for AD or the cognitive phenotype. This precluded reverse MR for Gc_u, as no variants reached the genome-wide significance threshold required for instrument selection. Of the 96 *g*-associated proteins, 95 were assessed in reverse MR, corresponding to 98 protein measurements, as TNF was represented by four distinct Olink assays. Reverse MR estimates were available for AD, Gc_corr, Gf_corr and Gf_u. Figure 3A summarises the reverse MR findings in relation to the observational protein–cognition associations.

**Figure 3.**
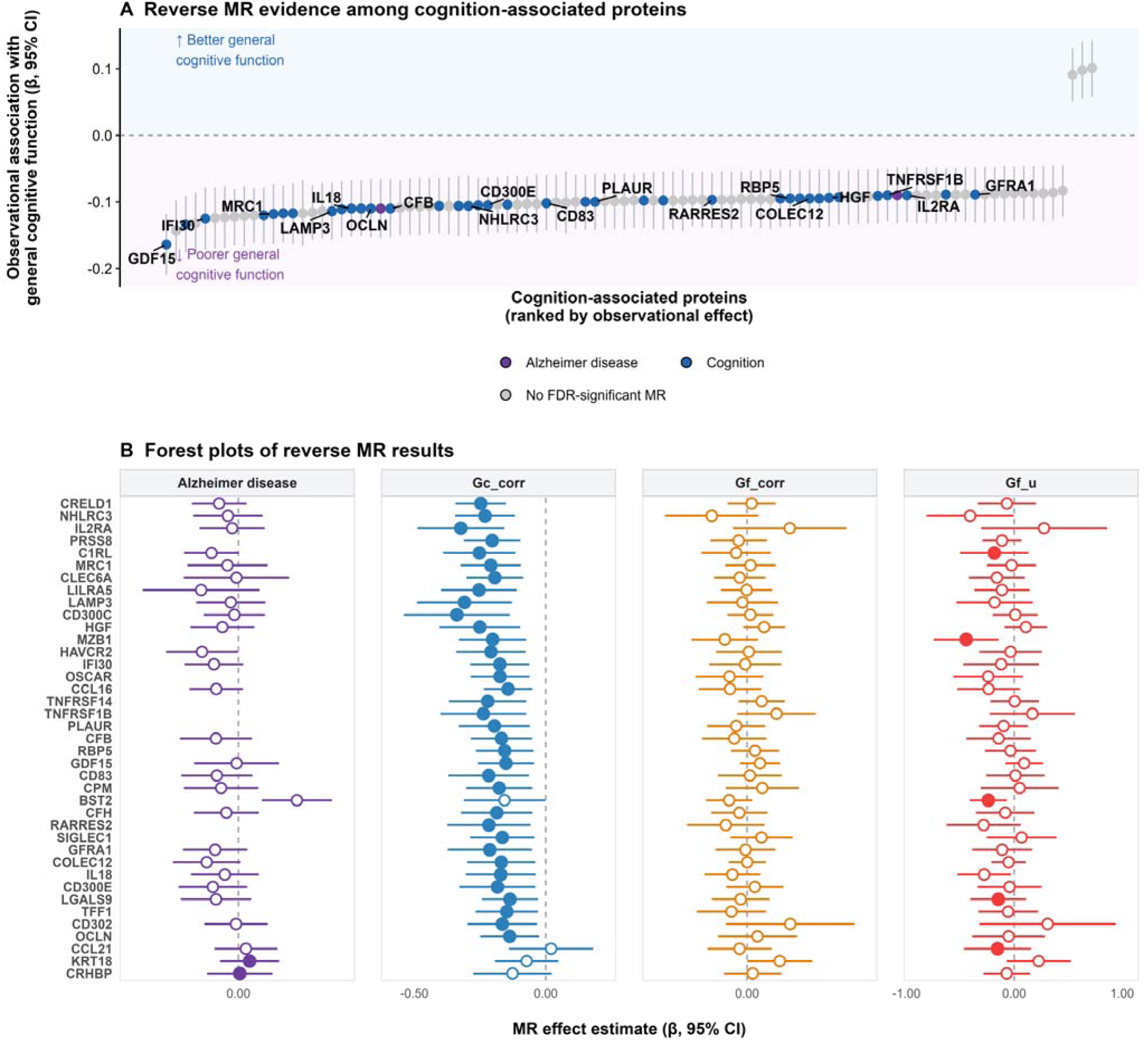
Reverse Mendelian randomisation (MR) assessment of the effects of Alzheimer’s disease (AD) susceptibility and cognitive function on circulating protein levels. **(A)** Summary of reverse MR findings for proteins ranked according to their observational association with general cognitive function (g). Points represent observational effect estimates (β) and 95% confidence intervals (CIs) for the association between plasma protein concentrations and g, while colours indicate evidence from reverse MR analyses: AD susceptibility only (purple), cognition only (blue), both AD susceptibility and cognitive function (red), or no false discovery rate (FDR)-significant MR association (grey). The horizontal dashed line indicates the null observational effect (β = 0). **(B)** Forest plots of reverse MR estimates, with genetic liability to AD and cognitive phenotypes as exposures and circulating protein levels as outcomes. Points represent MR effect estimates (β), and horizontal lines indicate 95% CIs; where CIs are not visible, they are narrower than the plotted points. The vertical dashed line denotes the null (β = 0). Filled points indicate associations that survived FDR correction, whereas open points indicate associations that did not. Reverse cognitive analyses were available for overall crystallized knowledge (Gc_corr), overall fluid reasoning (Gf_corr), and fluid reasoning independent of shared genetic variance with reaction time (Gf_u).

For clinically diagnosed AD, two associations survived multiple-testing correction: higher genetically predicted AD susceptibility was associated with higher circulating CRHBP levels (β = 0.057, 95% CI = 0.028 to 0.087, FDR-adjusted *p* = 0.0159) and KRT18 levels (β = 0.051, 95% CI = 0.021 to 0.081, FDR-adjusted *p* = 0.0446). For cognitive phenotypes, genetically predicted Gc_corr was associated with circulating levels of 35 protein measurements after FDR correction, with the most statistically significant association observed for CRELD1 (β = −0.248, 95% CI = −0.343 to −0.152, FDR-adjusted *p* = 4.20 × 10^−5^). CRELD1 was also associated with Gc_corr in the forward MR analysis, providing evidence consistent with a potentially bidirectional relationship. Five associations with Gf_u survived FDR correction: C1RL, MZB1, CCL21, BST2 and LGALS9, with the strongest statistical evidence observed for C1RL (β = −0.437, 95% CI = −0.645 to −0.229, FDR-adjusted *p* = 0.0037). No associations with Gf_corr survived FDR correction (Figure 3B and Supplementary Table 16).

Secondary reverse MR analyses were performed to assess the consistency of associations across alternative AD and cognitive GWAS datasets. For AD, the primary associations with CRHBP and KRT18 were not replicated among the reported significant associations in the secondary AD datasets, although additional associations were identified (Supplementary Table 17). For cognitive phenotypes, several proteins identified in the primary reverse MR analyses were also associated with intelligence, reaction time and common executive function in secondary analyses. Reverse MR could not be performed for verbal-numerical reasoning because no suitable genetic instruments remained after variant matching and harmonisation.

### Robustness analyses for reverse MR findings

Across the 35 Gc_corr associations, all weighted-median estimates were directionally concordant with the IVW estimates, as were 33/35 weighted-mode and 30/35 MR-Egger estimates. No association changed direction in leave-one-out analyses. The two AD associations and five Gf_u associations likewise retained consistent directions of effect in leave-one-out analyses (Supplementary Table 18).

### MR assumption checks for reverse MR findings

Evidence of heterogeneity was observed for 12 Gc_corr associations, four Gf_u associations and the CRHBP–AD association (all *p* ≤ 0.048; Supplementary Table 18). The MR-Egger intercept indicated potential directional pleiotropy for the Gc_corr associations with CD300C (*p* = 0.036) and IFI30 (*p* = 0.021). MR-PRESSO global tests were significant for eight Gc_corr associations and four Gf_u associations, with outlier variants identified for CD83–Gc_corr and C1RL–Gf_u, LGALS9–Gf_u and MZB1–Gf_u (Supplementary Table 18).

### Analysis using INTERVAL pQTL instruments

To assess the robustness of the primary MR findings to the choice of pQTL instrument source, analyses were repeated using pQTL instruments from the INTERVAL study (Sun et al., 2018). Of the proteins showing FDR-significant associations in the primary forward MR analyses, three of the ten AD-associated proteins (GDF15, ICAM1 and LILRA5) and one of the three cognition-associated proteins (CRELD1) could be evaluated using INTERVAL instruments.

Of the primary AD findings that could be evaluated, LILRA5 replicated most consistently. Higher genetically predicted LILRA5 levels were associated with lower AD risk across two available INTERVAL protein measurements, reflecting separate assays for the same protein (β = −0.174, 95% CI = −0.235 to −0.113, FDR-adjusted *p* = 4.54 × 10^−7^; β = −0.091, 95% CI = −0.127 to −0.056, FDR-adjusted *p* = 6.69 × 10^−6^), consistent in direction with the primary analysis. ICAM1 levels were associated with AD susceptibility (β = −0.012, 95% CI = −0.020 to −0.004, FDR-adjusted *p* = 0.032); however, the direction of effect was opposite to that observed in the primary analysis. The association between genetically predicted GDF15 levels and AD susceptibility was nominally significant (β = 0.029, 95% CI = 0.002 to 0.056, *p* = 0.038), and directionally concordant with the primary analysis, but did not survive FDR correction (FDR-adjusted *p* = 0.183). The association between genetically predicted CRELD1 and Gc_corr was not replicated in INTERVAL (Supplementary Table 19).

In reverse MR using the INTERVAL protein GWASs as outcomes, no associations with genetically predicted liability to AD, Gc_corr, Gf_corr or Gf_u survived FDR correction (Supplementary Table 20). Sensitivity analyses for the INTERVAL-based MR analyses are provided in Supplementary Tables 21–24.

### Colocalisation analyses reveal shared genetic signals underlying selected MR associations

Colocalisation analyses were performed to determine whether the genetic associations underlying significant MR results were consistent with a shared causal signal influencing both protein abundance and the corresponding AD or cognitive phenotype. Approximate Bayes factor (ABF) colocalisation was initially performed using ±250 kb and ±1 Mb windows. As the ABF approach assumes a single causal variant for each trait within a region, multi-signal SuSiE colocalisation was subsequently used where possible to account for multiple independent association signals. Where SuSiE was evaluable, greater weight was therefore given to the SuSiE results when interpreting evidence for a shared causal signal.

Among the significant forward MR associations, three protein–AD associations were evaluable using SuSiE: PILRA–AD, LILRA5–AD and GDF15–AD. Strong evidence of colocalisation was observed for PILRA–AD and LILRA5–AD. For PILRA–AD, ABF did not support colocalisation within the ±250 kb window (PP.H4 = 0.002) but provided strong support within the ±1 Mb window (PP.H4 = 0.987), indicating sensitivity to the genomic window considered. Within the ±1 Mb region, SuSiE identified ten independent signals for circulating PILRA levels and one for AD susceptibility, with strong colocalisation between signals represented by rs1859788 for both traits (PP.H4 = 0.986; PP.H3 = 0.014). For LILRA5–AD, the single-signal ABF analysis favoured distinct causal variants at both the ±250 kb and ±1 Mb windows (PP.H3 = 0.983; PP.H4 = 0.017 for both). In contrast, SuSiE identified nine protein-associated signals and three AD-associated signals, with strong evidence of colocalisation between the signals represented by rs34450379 for LILRA5 and rs12984029 for AD (PP.H4 = 0.980; PP.H3 = 0.020). This difference is consistent with the presence of multiple independent association signals within the locus.

For GDF15–AD, both ABF and SuSiE favoured distinct causal signals. ABF yielded PP.H3 = 1.000 and PP.H4 = 3.22 × 10^−6^ at both genomic windows, while the maximum SuSiE PP.H4 was 2.14 × 10^−6^. The remaining FDR-significant forward MR associations, comprising both AD and cognitive associations, could not be evaluated using SuSiE because an identifiable SuSiE signal was not obtained for both traits. ABF colocalisation results for all FDR-significant forward MR associations are presented in Supplementary Table 25, with SuSiE results presented in Supplementary Table 26.

For significant reverse cognition-to-protein MR associations, locus-specific SuSiE colocalisation was evaluated separately at each independent cognitive locus contributing an MR instrument, reflecting the presence of multiple independent loci underlying the cognitive phenotypes. This resulted in 955 protein–cognition locus combinations, of which 17 comparisons, corresponding to 13 unique proteins, were evaluable using SuSiE. Four showed strong evidence of a shared causal signal: Gc_corr–CD300C (PP.H4 = 0.941), Gc_corr–LAMP3 (PP.H4 = 0.939), Gc_corr–IL2RA (PP.H4 = 0.932) and Gc_corr–HGF (PP.H4 = 0.877). All four mapped to the same Gc_corr locus indexed by rs13126505 and, therefore, represent evidence arising from a single shared genomic region rather than four independent cognition loci. The remaining 13 evaluable comparisons favoured distinct causal signals.

The significant reverse AD-to-protein MR associations for CRHBP and KRT18 were also evaluated using locus-specific SuSiE colocalisation across 156 protein–AD locus combinations. Of these, only three comparisons were evaluable, primarily because SuSiE did not identify suitable protein-associated signals in most comparisons. Specifically, 143 comparisons lacked identifiable protein-associated signals, eight lacked identifiable signals for either trait, and two were non-evaluable because the AD SuSiE model did not converge. None of the three evaluable comparisons provided strong evidence of a shared causal signal. For CRHBP–AD, the evaluable loci indexed by rs7232 and rs2526378 favoured distinct causal signals (PP.H3 = 0.833 and 0.992, respectively). Similarly, the evaluable KRT18–AD locus indexed by rs1985157 favoured distinct signals (PP.H3 = 0.99999).

## Discussion

In this study, we integrated observational proteomics, bidirectional MR, and Bayesian colocalisation analyses to investigate the biological mechanisms linking general cognitive function (*g*) with AD susceptibility. We identified 96 plasma proteins associated with *g*; these were enriched for proteins with roles in immune function and inflammatory signalling. Genetic analyses suggested that some of these proteins may be causally relevant to AD susceptibility and/or cognitive phenotypes, with co-localisation analyses indicating the presence of a shared causal variant at a subset of loci.

The enrichment of *g*-associated proteins for immune and inflammatory pathways is consistent with previous studies implicating cytokine-, chemokine- and immune-related processes in cognitive function and cognitive ageing (Harris et al., 2020; Tin et al., 2023; Walker et al., 2024; Gong et al., 2025). Notably, 93 of the 96 proteins associated with *g* showed negative associations with cognitive performance, a pattern that remained consistent across sensitivity analyses. Similar inverse associations involving immune- and inflammation-related proteins have been reported in previous proteomic studies (Harris et al., 2020; Tin et al., 2023; Walker et al., 2024). However, as the Olink Explore 3072 platform includes proteins selected to represent disease-related biological processes, including inflammation, this predominance of negative associations should not be interpreted as a general increase in circulating protein abundance among individuals with poorer cognitive performance. Although these findings support a potential role for systemic immune and inflammatory processes in individual differences in cognitive function, whether such processes contribute to cognitive differences or reflect consequences of ageing and comorbidity remains uncertain.

MR analyses indicated that a subset of the proteins associated with *g* in the observational analyses may have causal relevance to AD susceptibility and cognitive function. The strongest convergent evidence was observed for PILRA: higher circulating PILRA was observationally associated with poorer general cognitive function, while higher genetically predicted PILRA was associated with greater AD susceptibility and lower crystallized cognitive function. Evidence of heterogeneity was observed for both PILRA–AD and PILRA–Gc_corr, and the MR-Egger intercept for PILRA–AD provided borderline evidence of directional pleiotropy. However, estimates were directionally concordant across alternative MR estimators, no leave-one-out analysis changed the direction of effect, and MR-PRESSO did not identify an individual outlier variant for correction. These findings warrant some caution in causal interpretation but suggest that the associations were not driven by a single influential variant. Colocalisation strongly supported a shared causal signal for PILRA protein levels and AD susceptibility. In contrast, the PILRA–Gc_corr association showed little evidence of colocalization.

PILRA is an inhibitory receptor expressed on innate immune cells, including microglia. The variant identified as contributing to both PILRA levels and AD susceptibility, rs1859788, encodes the G78R missense substitution. Previous studies have identified the A allele of rs1859788 as protective against AD, potentially through reduced ligand binding, inhibitory microglial signalling and HSV-1 entry (Rathore et al., 2018). This is consistent with our finding that higher genetically predicted PILRA levels were associated with greater AD susceptibility, as previous Olink-based analyses have shown that the protective A allele is associated with lower measured PILRA levels. More recent work reported enrichment of the protective G78R variant among cognitively healthy centenarians and showed that loss of PILRA function improved microglial immunometabolism and reduced amyloid pathology in cellular and chimeric mouse models. A ligand-blocking PILRA antibody produced similar effects, supporting PILRA as a potentially tractable therapeutic target for AD (Weerakkody et al., 2025). Another MR study using Olink pQTL data from UK Biobank (Belbasis et al., 2025) also identified higher PILRA levels as being associated with greater AD susceptibility, with colocalisation analysis implicating rs1859788. However, Belbasis et al. (2025) also identified a significant MR association and colocalisation between PILRA and AD using deCODE SomaScan pQTLs, but with an opposite direction of effect. This discrepancy may reflect differences in the PILRA proteoforms measured by Olink and SomaScan, highlighting the need for caution when interpreting the direction of protein effects.

Other notable findings included associations between LILRA5 and GDF15 levels and AD susceptibility. Higher genetically predicted LILRA5 levels were associated with lower AD risk, with SuSiE colocalisation providing strong evidence of a shared genetic signal. Higher genetically predicted GDF15 levels were associated with increased AD risk; however, colocalisation analyses favoured distinct causal signals. These contrasting findings highlight the importance of considering MR and colocalisation together, as a statistically significant MR association does not necessarily indicate that the protein and outcome associations at a locus arise from the same underlying causal variant.

Reverse MR identified associations between genetic propensity for crystallised knowledge (Gc_corr) and circulating levels of 35 proteins. Colocalisation was evaluable for 17 protein–locus comparisons, corresponding to 13 unique proteins, with evidence of a shared causal signal for four proteins: CD300C, LAMP3, IL2RA and HGF. Importantly, all four colocalised associations arose from the same Gc_corr locus indexed by rs13126505, located within an intron of B Cell Scaffold Protein with Ankyrin Repeats 1 (BANK1). BANK1 encodes an adaptor protein involved in B-cell receptor signalling and immune-cell activation, suggesting that this locus may influence both cognitive function and multiple circulating immune-related proteins through a shared immunoregulatory mechanism rather than through four independent protein-specific pathways. The remaining evaluable reverse cognition associations favoured distinct causal signals, suggesting that their corresponding protein and cognition associations were unlikely to arise from the same underlying causal variant.

More broadly, the reverse MR findings suggest that genetic propensity for cognitive function may be associated with systemic proteomic variation, although they should not be interpreted as showing that cognitive performance itself directly alters circulating protein concentrations. CRELD1 was particularly notable because it was associated with Gc_corr in both forward and reverse MR. However, bidirectional MR associations do not necessarily establish a biological feedback loop, as they may reflect shared genetic influences or violations of MR assumptions. Several additional proteins showed reverse MR associations with Gc_corr but could not be evaluated using SuSiE, meaning that the absence of colocalisation evidence reflects limitations of the available genetic signals rather than evidence against a shared causal mechanism. The predominance of reverse associations for Gc_corr rather than fluid reasoning may partly reflect differences in statistical power: the Gc_corr GWAS had a substantially larger effective sample size and more genome-wide significant instruments than the fluid-reasoning phenotypes. Accordingly, this pattern should not necessarily be interpreted as evidence that circulating proteins are more often associated with crystallised knowledge than fluid cognition.

A key strength of the present study is the integration of observational and genetic epidemiological approaches. Where suitable genetic instruments were available, MR and colocalisation analyses enabled the prioritisation of cognitive function-associated proteins with potential causal relevance to AD susceptibility and cognitive function. Each approach was subject to its own limitations. For example, the observational analyses were cross-sectional and potentially confounded, whilst MR and colocalisation analyses could not be performed for all proteins due to limitations in the availability of suitable genetic instruments or identifiable association signals. Moreover, although MR can provide evidence consistent with causal relationships, its validity depends on assumptions that cannot always be fully verified (Sanderson et al., 2022). In particular, the exclusion restriction assumption requires genetic instruments to influence the outcome only through the exposure of interest, rather than through alternative biological pathways. Although sensitivity analyses can identify evidence suggestive of horizontal pleiotropy, they cannot definitively establish that this assumption is satisfied.

Potential sample overlap between the protein and cognitive GWAS datasets is another consideration, as overlap can increase weak-instrument bias in two-sample MR. However, the magnitude and direction of this bias depend on the degree of sample overlap, instrument strength and underlying confounding. Sample overlap between the pQTL and AD GWAS datasets was expected to be limited, whereas greater overlap was possible between the pQTL and cognition GWAS datasets because of their inclusion of UK Biobank participants. Nevertheless, the extent of overlap was not quantified, and the potential for bias cannot be excluded.

An additional consideration is the measurement of cognitive function. General cognitive function was derived from four UK Biobank cognitive tests, which capture meaningful individual differences in cognition but do not constitute a comprehensive neuropsychological assessment. Previous work using these measures has shown that they are moderately intercorrelated and support the derivation of a general cognitive component, providing a rationale for using *g* as a summary measure that is less dependent on the properties or measurement error of any individual test (Lyall et al., 2016). Nevertheless, the available measures may represent some cognitive domains more strongly than others, and focusing on *g* may obscure protein associations that are specific to particular cognitive domains.

A further limitation is that the observational analyses were conducted in individuals of European ancestry, limiting generalisability to other populations. UK Biobank participants are also subject to healthy-volunteer selection and tend to be healthier and less socioeconomically deprived than the general population, which may influence the distribution of both cognitive and proteomic traits (Fry et al., 2017). The GWAS results used in the genetic analyses were also predominantly derived from participants of European ancestry, further limiting generalisability. Additionally, although the Olink Explore platform provides broad proteomic coverage, it does not capture the complete circulating proteome. The sample size of the observational analyses may also have limited statistical power to detect smaller protein–cognition associations. Furthermore, circulating plasma proteins may not reflect protein concentrations or biological processes within the central nervous system, and the pQTL datasets used for MR predominantly capture genetic influences on protein levels measured in blood.

In conclusion, proteins associated with general cognitive function showed substantial enrichment for immune and inflammatory processes, while genetic follow-up prioritised a subset of proteins with evidence consistent with potential causal relevance to AD susceptibility or cognitive function. The clearest convergence across observational, MR and colocalisation analyses was observed for PILRA, with additional support for LILRA5, whereas findings such as GDF15 highlighted the importance of distinguishing MR association from shared causal variation. Together, these results suggest that specific components of the cognition-associated proteomic signature, rather than the signature as a whole, may be informative for understanding biological pathways linking cognitive function with AD susceptibility.

## Supporting information

Supplementary_Methods_Integrating_UK_Biobank_proteomics

Supplementary_Tables_Integrating_UK_Biobank_proteomics

## Data Availability

Observational analyses were conducted using data from the UK Biobank (UKB) Research Analysis Platform. Summary statistics used in the Mendelian randomisation and colocalisation analyses are publicly available through the NHGRI-EBI GWAS Catalog (https://www.ebi.ac.uk/gwas/) and associated repositories. Proteomic pQTL summary statistics were obtained from Sun et al. (2023) via the UK Biobank Pharma Proteomics Project resource (http://ukb-ppp.gwas.eu/) and from Sun et al. (2018) via the GWAS Catalog (https://www.ebi.ac.uk/gwas/publications/29875488). Alzheimer's disease GWAS summary statistics were obtained from four studies (EADB et al., 2026: GCST90704647; Bellenguez et al., 2022: GCST90027158; Kunkle et al., 2019: GCST007511; and Wightman et al., 2021: GCST013196). Cognitive GWAS summary statistics were obtained for fluid reasoning (Londono-Correa et al., 2026: GCST90827738); crystallized knowledge (Londono-Correa et al., 2026: GCST90827739); fluid reasoning unique of reaction time (Londono-Correa et al., 2026: GCST90827740); crystallized knowledge unique of fluid reasoning and reaction time (Londono-Correa et al., 2026: GCST90827741); reaction time (Davies et al., 2018: GCST006268); verbal-numerical reasoning (Davies et al., 2016: GCST003498); memory (Davies et al., 2016: GCST003497); reaction time (Davies et al., 2016: GCST003499); common executive function (Hatoum et al., 2022: GCST90162547); and intelligence (Savage et al., 2018: GCST006250).

## Author contrbutions

Concept and Design: JP Flint, C Miles, SJ Hiscox, RM Walker; Data analysis: JP Flint, C Miles, SJ Hiscox; Drafting of the manuscript: JP Flint, RM Walker; Critical revision of the manuscript: all authors.

## Acknowledgments

This research has been conducted using the UK Biobank Resource under Application Number 106223.

## Availability of data and materials

Observational analyses were conducted using data from the UK Biobank (UKB) Research Analysis Platform. Summary statistics used in the Mendelian randomisation and colocalisation analyses are publicly available through the NHGRI-EBI GWAS Catalog (https://www.ebi.ac.uk/gwas/) and associated repositories. Proteomic pQTL summary statistics were obtained from Sun et al. (2023) via the UK Biobank Pharma Proteomics Project resource (http://ukb-ppp.gwas.eu/) and from Sun et al. (2018) via the GWAS Catalog (https://www.ebi.ac.uk/gwas/publications/29875488). Alzheimer’s disease GWAS summary statistics were obtained from three studies (EADB et al. 2026: GCST90704647; Bellenguez et al., 2022: GCST90027158; Kunkle et al., 2019: GCST007511; and Wightman et al., 2021: GCST013196). Cognitive GWAS summary statistics were obtained for: fluid reasoning (Londono-Correa et al., 2026: GCST90827738), crystallized knowledge (Londono-Correa et al., 2026: GCST90827739); fluid reasoning unique of reaction time (Londono-Correa et al., 2026: GCST90827740), crystallized knowledge unique of fluid reasoning and reaction time (Londono-Correa et al., 2026: GCST90827741), reaction time (Davies et al., 2018: GCST006268); verbal-numerical reasoning (Davies et al., 2016: GCST003498), memory (Davies et al., 2016: GCST003497), reaction time (Davies et al., 2016: GCST003499); common executive function (Hatoum et al., 2022: GCST90162547), and intelligence (Savage et al., 2018: GCST006250).

