## Supplementary_Methods_Integrating_UK_Biobank_proteomics for "Integrating UK Biobank proteomics and Mendelian randomisation to investigate cognitive function and Alzheimer’s disease"

**Cognitive test measures**

General cognitive function, g, was derived from four cognitive tests administered at the UK Biobank baseline assessment (instance 0) (Lyall et al., 2016).

*Numeric memory (Field 20240)*

Participants were shown a two-digit number, which disappeared after a brief presentation period, and were then asked to enter the number in reverse order. Following each correct response, the sequence increased by one digit, up to a maximum of 12 digits. The maximum number of digits correctly remembered was used in the calculation of g.

Reaction time (Field 20023). Participants completed a timed symbol-matching task in which they indicated as quickly as possible whether pairs of cards matched. Mean reaction time was calculated across rounds containing matching cards. Prior to inclusion in g, reaction time was reverse-coded so that higher scores represented better cognitive performance and was ln(x)-transformed to reduce positive skew.

*Fluid intelligence/verbal-numerical reasoning (Field 20016)*

Participants answered up to 13 logic and reasoning questions within a two-minute time limit. The number of correct responses was used in the calculation of g.

*Pairs matching (Field 399)*

Participants were asked to remember the locations of six matching pairs of cards, which were initially displayed face up and then turned over. Participants subsequently identified the matching pairs, with the recorded score representing the number of errors made. Prior to inclusion in g, this measure was reverse-coded so that higher scores represented better cognitive performance and was ln(x + 1)-transformed to reduce positive skew while accommodating zero values.

*Data pre-processing*

Before transformation, values more than three standard deviations from the mean were Winsorised to the corresponding upper or lower threshold. Following the test-specific transformations described above, each cognitive measure was standardised to a mean of zero and standard deviation of one. Principal components analysis was then performed, and the first unrotated principal component was extracted as the measure of general cognitive function, g, following Lyall et al. (2016).

**UKB-PPP participant selection and proteomic processing**

Proteomic profiling was conducted in 54,219 UK Biobank participants using the antibody-based Olink Explore 3072 proximity extension assay (PEA) (Sun et al., 2023). The UKB-PPP sample comprised 46,595 participants randomly selected from the baseline cohort, 6,376 participants selected by consortium members to enrich for a range of diseases, and 1,268 participants who participated in a COVID-19 sub-study. The randomly selected subset has previously been shown to be broadly representative of the wider UK Biobank cohort, whereas the consortium-selected subset was enriched for 119 diseases (Sun et al., 2023).

Protein measurements were provided in normalised protein expression (NPX) units following UKB-PPP quality-control and normalisation procedures. No additional preprocessing of this data was undertaken for the present study. One protein, GLIPR1 (glioma pathogenesis-related protein), was excluded because of a high level of missingness, meaning measurements for 2,922 proteins were available for analysis. Proteomic measurements from the baseline assessment (instance 0) were used.

**Functional and tissue-specific expression enrichment analyses**

Proteins significantly associated with g formed the target set and were assessed for enrichment relative to the full set of 2,922 proteins using the GENE2FUNC module of FUMA (Watanabe et al., 2017) with default parameter settings. Gene Ontology analyses assessed over-representation in Biological Process (BP), Molecular Function (MF), and Cellular Component (CC) categories, and pathway analyses assessed Kyoto Encyclopedia of Genes and Genomes (KEGG) pathways. Tissue-specific expression enrichment analyses were performed using the GTEx v8 30 general tissue types and GTEx v8 54 tissue types reference panels. Each type of enrichment analysis was performed using hypergeometric tests, with Benjamini–Hochberg FDR correction was applied separately within each enrichment analysis; FDR-adjusted p < 0.05 was considered statistically significant.

**Mendelian randomisation analyses of cognitive function-associated proteins and AD and cognitive outcomes**

The primary cognitive outcomes comprised four Genomic SEM-derived phenotypes reported by Londono-Correa et al. (2026): crystallised knowledge (Gc_corr; effective N = 438,582), unique crystallised knowledge (Gc_u; effective N = 172,301), fluid reasoning (Gf_corr; effective N = 89,594), and unique fluid reasoning (Gf_u; effective N = 117,637).

Secondary AD analyses included GWASs reported by Kunkle et al. (2019), Bellenguez et al. (2022) and Wightman et al. (2021). Secondary cognitive datasets included GWASs of general intelligence, reaction time, verbal-numerical reasoning, memory and common executive function (Supplementary Table 1).

**Selection of protein exposures and genetic instruments**

Additional instrument-selection parameters included LD clumping using a European-ancestry reference panel from the 1000 Genomes Project within a 10,000-kb window. Variants within the major histocompatibility complex (MHC; chr6:25,000,000–34,000,000) and APOE locus (chr19:44,909,039–45,912,650), based on the GRCh37/hg19 reference genome, were excluded because of their complex linkage disequilibrium structure and potential for pleiotropic effects. Instrument strength was assessed using the per-variant F-statistic, approximated as β²/SE²

For reverse MR, genome-wide significant variants (*p* < 5 × 10⁻⁸) associated with AD and the cognitive phenotypes were LD-clumped using the same parameters applied to the protein instruments (r² < 0.001 within a 10,000-kb window), before harmonisation with the protein outcome datasets.

**Data harmonisation**

Exposure and outcome summary statistics were harmonised to ensure that effect estimates corresponded to the same effect allele. Harmonisation was performed using the `harmonise_data()` function in the TwoSampleMR R package (`action = 2`; Hemani et al., 2018), with variants that could not be reliably harmonised excluded prior to MR analysis.

**INTERVAL proteomic GWAS dataset**

Plasma pQTL summary statistics from the INTERVAL study (Sun et al., 2018) were obtained from the NHGRI-EBI GWAS Catalog. The study included 3,301 participants of European ancestry and measured plasma proteins using the SOMAscan platform, with 2,994 unique proteins or protein complexes included in GWAS analyses.

**Bayesian colocalisation analyses**

For each protein, the lead *cis*-pQTL was defined as the variant with the lowest *p*-value within the *cis* region of the encoding gene. Genomic windows of ±250 kb and ±1 Mb surrounding the lead *cis*-pQTL were extracted from the protein and corresponding outcome GWAS summary statistics. Variants were harmonised between datasets, ambiguous palindromic variants were excluded, and regions containing fewer than 100 overlapping harmonised variants were excluded to ensure sufficient variant coverage for colocalisation analysis.

Protein exposures and cognitive outcomes were treated as quantitative traits, whereas AD was modelled as a case-control trait using the corresponding study-specific case fraction. Prior probabilities were set to *p*1 = 1 × 10⁻⁴, *p*2 = 1 × 10⁻⁴ and *p*12 = 1 × 10⁻⁶. Posterior probabilities were estimated for the five standard hypotheses: no association with either trait (PP.H0), association with the protein only (PP.H1), association with the outcome only (PP.H2), association with both traits through distinct causal variants (PP.H3), and association with both traits through a shared causal variant (PP.H4).

SuSiE analyses were performed for protein–outcome associations surviving FDR correction in either the forward or reverse primary MR analyses, with associations significant in both directions considered as a single protein–outcome pair. HAVCR2–AD was additionally evaluated in an exploratory analysis because it showed strong evidence of colocalisation in the initial ABF analysis. SuSiE fine-mapping was performed separately for the protein and outcome within ±1 Mb regions, followed by colocalisation of the identified signals. Where multiple signals were present, posterior probabilities were estimated for each protein–outcome signal pair, and the maximum PP.H4 was used to summarise evidence for a shared causal signal.

For significant reverse MR associations, locus-specific SuSiE colocalisation was performed separately at each independent genetic instrument locus for the exposure phenotype and its corresponding protein outcome. This approach was applied to both cognition-to-protein and AD-to-protein associations to assess evidence of shared genetic signals across the independent loci contributing to the MR estimates.

**Software**

Analyses were performed in R version 4.3.1 (R Core Team, 2023), including analyses conducted using the UK Biobank Research Analysis Platform. Key R packages included psych for principal components analysis (Revelle, 2026), GPArotation for factor rotation (Bernaards & Jennrich, 2005), and poolr for estimation of the effective number of independent tests (Cinar & Viechtbauer, 2022). Mendelian randomisation analyses were performed using TwoSampleMR (Hemani et al., 2018), with MRPRESSO used to assess horizontal pleiotropy and identify potential outlier variants (Verbanck, 2023; Verbanck et al., 2018). Bayesian colocalisation analyses were performed using coloc (Giambartolomei et al., 2014). PLINK was additionally used for linkage disequilibrium clumping and genetic quality-control procedures (Purcell et al., 2007).
